# Trends, determinants and help-seeking for intimate partner violence among women in union in Rwanda, 2005–2025: analysis of five Demographic and Health Surveys

**DOI:** 10.64898/2026.12.23.26371397

**Authors:** Atem Bethel Ajong, Maiya Grace Block Ngaybe, Cavin Epie Bekolo, Djam Chefor Alain, Blaise Mbuomboh Liwo, Zabdielle Blonde Goufack Kenfack, Brunelle Carlie Kenfack, Bruno Kenfack

## Abstract

**Background:** Rwanda has invested heavily in laws and services against gender-based violence, yet trends in intimate partner violence (IPV) have not been examined across all its surveys. We assessed trends, determinants, sources of change and help-seeking for IPV among women in union, 2005–2025.

**Methods:** We pooled the domestic violence modules of the 2005, 2010, 2014–15, 2019–20 and 2025 Rwanda Demographic and Health Surveys (11,699 women aged 15–49 in union). The main outcome was physical or sexual IPV in the past 12 months. We used design-based estimation, survey logistic regression, pooled and two-level models, multivariate decomposition and projection to 2050.

**Results:** Past-12-month physical or sexual IPV was 23.4% in 2005, 47.9% in 2010, 21.4% in 2014–15, 24.5% in 2019–20 and 24.7% in 2025. Emotional IPV rose from 7.3% to 34.1%. In 2025, IPV was strongly associated with a partner who was often drunk (aOR 22.24, 95% CI 15.25–32.43) or sometimes drunk (aOR 6.32), polygyny (aOR 2.37), no say in household decisions (aOR 2.33), cohabitation, justifying wife-beating and witnessing interparental violence; the richest quintile had lower odds (aOR 0.47). Between 2005 and 2025, compositional improvements (chiefly fewer partners who got drunk and more women taking part in household decisions) would have lowered IPV by 6.7 percentage points, but stronger associations, chiefly with partner alcohol use, offset them. About half of women with IPV sought help (47.2% in 2025); under 9% turned to police, health, legal or social services in any survey. Without new action, IPV is projected to remain near 26.4% in 2050.

**Conclusions:** One in four women in union in Rwanda still experiences physical or sexual IPV each year, with no decline over two decades and rising emotional abuse. Prevention should target harmful alcohol use, household decision-making and norms that condone violence, and formal services need to become reachable for survivors.

## Introduction

Intimate partner violence (IPV) is the most common form of violence against women. Worldwide, an estimated 26% of ever-partnered women aged 15 years or older have experienced physical or sexual violence by a partner during their lives, and 10% in the past year, with the highest burden in low-income countries and sub-Saharan Africa [1–4]. IPV causes injury and death [5], poor physical and mental health [6–8], HIV infection [9], and unintended pregnancy, abortion and reduced contraceptive use [10,11]. Eliminating all forms of violence against women is target 5.2 of the Sustainable Development Goals, monitored through the proportion of ever-partnered women subjected to physical, sexual or psychological violence by a partner in the previous 12 months [12].

IPV arises from factors that operate at several levels [13,14]. Studies from many countries link it to individual and relationship characteristics such as young age, low education, exposure to violence in childhood, a partner’s alcohol use, polygyny and controlling behaviour, and to community and societal factors such as poverty, norms that justify wife-beating and gender inequality in law and in the economy [15–19]. A partner’s alcohol use is one of the most consistent correlates of IPV [20,21]. The roles of women’s education, employment, wealth and decision-making are less consistent and may differ by setting [22–26].

Rwanda offers an unusual setting in which to study change in IPV. After the 1994 genocide the country adopted a constitution with strong gender provisions, elected a parliament with a majority of women and passed a law on the prevention and punishment of gender-based violence in 2008; it has since expanded Isange One Stop Centres and police gender desks [27]. Rwanda has also hosted some of the best-known IPV prevention trials in Africa, which showed that couples curricula and community activism can reduce IPV [28,29]. Yet earlier studies found that IPV was common [30,31], that reported prevalence was higher in 2010 than in 2005 [27], and that it rose again between 2014–15 and 2019–20 [32]. Qualitative work suggests that women’s responses to violence are shaped by economic dependence and social expectations of marriage [33].

Existing studies cover at most two surveys and do not separate changes in the population’s characteristics from changes in how these characteristics relate to IPV. They also say little about whether women seek help, although help-seeking shows whether services reach survivors [34,35]. The release of the 2025 Rwanda Demographic and Health Survey (DHS) now allows a 20-year view based on five domestic violence modules [36]. Similar trend analyses elsewhere in the region have helped to judge whether national responses are working [37].

This study therefore used all five Rwanda DHS rounds with a domestic violence module (2005–2025) to: (i) describe trends in physical, sexual and emotional IPV and controlling behaviours among women in union; (ii) identify the individual, partner, household and community factors associated with recent IPV and assess whether these associations changed over time; (iii) decompose the change in IPV into the parts explained by changes in population characteristics and by changes in their effects; (iv) describe help-seeking among women who experienced IPV; and (v) project IPV to 2050 under current trends.

## Materials and methods

### Study design and data sources

We conducted a secondary analysis of five nationally representative cross-sectional surveys: the 2005, 2010, 2014–15, 2019–20 and 2025 Rwanda DHS [36,38–41]. The surveys were implemented by the National Institute of Statistics of Rwanda with the Ministry of Health and technical assistance from ICF through the DHS Program. Each used a stratified two-stage cluster design: enumeration areas were selected with probability proportional to size, then households were selected systematically within each area. All women aged 15–49 in selected households were eligible for the individual interview. Other Rwanda surveys (DHS 1992 and 2000, the 2007–08 interim DHS and the 2013, 2017 and 2023 Malaria Indicator Surveys) did not include a domestic violence module and were not used.

In each survey, the domestic violence module was administered to one randomly selected eligible woman per household in the households selected for it. The module followed the DHS adaptation of the World Health Organization ethical and safety recommendations for research on violence against women: interviewers received specific training, only one woman per household was interviewed, the module was conducted in private and was skipped if privacy could not be ensured, and the interview could be stopped at any time [36,38,42]. A specific domestic violence weight corrects for the selection of one woman per household and for non-response.

### Study population

The study population was women aged 15–49 who were currently married or living with a partner (“in union”) and who were selected for and completed the domestic violence module. Fig 1 shows the selection: 2,336 women in 2005, 2,943 in 2010, 1,634 in 2014–15, 1,666 in 2019–20 and 3,120 in 2025, a total of 11,699. The partner questions (about the current partner) were answered by all selected women in union except one in 2014–15, and the analysis used only women who were actually asked. Two changes in DHS reporting conventions do not affect this population. First, the 2025 survey reports IPV for all ever-partnered women, including never-married women with a partner, whereas earlier surveys report it for ever-married women; all women in union are included in both definitions. Second, in 2005 the DHS published lifetime figures that counted 163 separated women who were not asked the partner questions as not having experienced violence; none of these women were in union. To confirm that our coding reproduces the official indicators, we recomputed 48 published DHS IPV indicators for the DHS reporting population (ever-married or ever-partnered women) and compared them with the values from the DHS Program STATcompiler [43]; all agreed within 0.1 percentage points (S1 Table).

**Fig 1.**
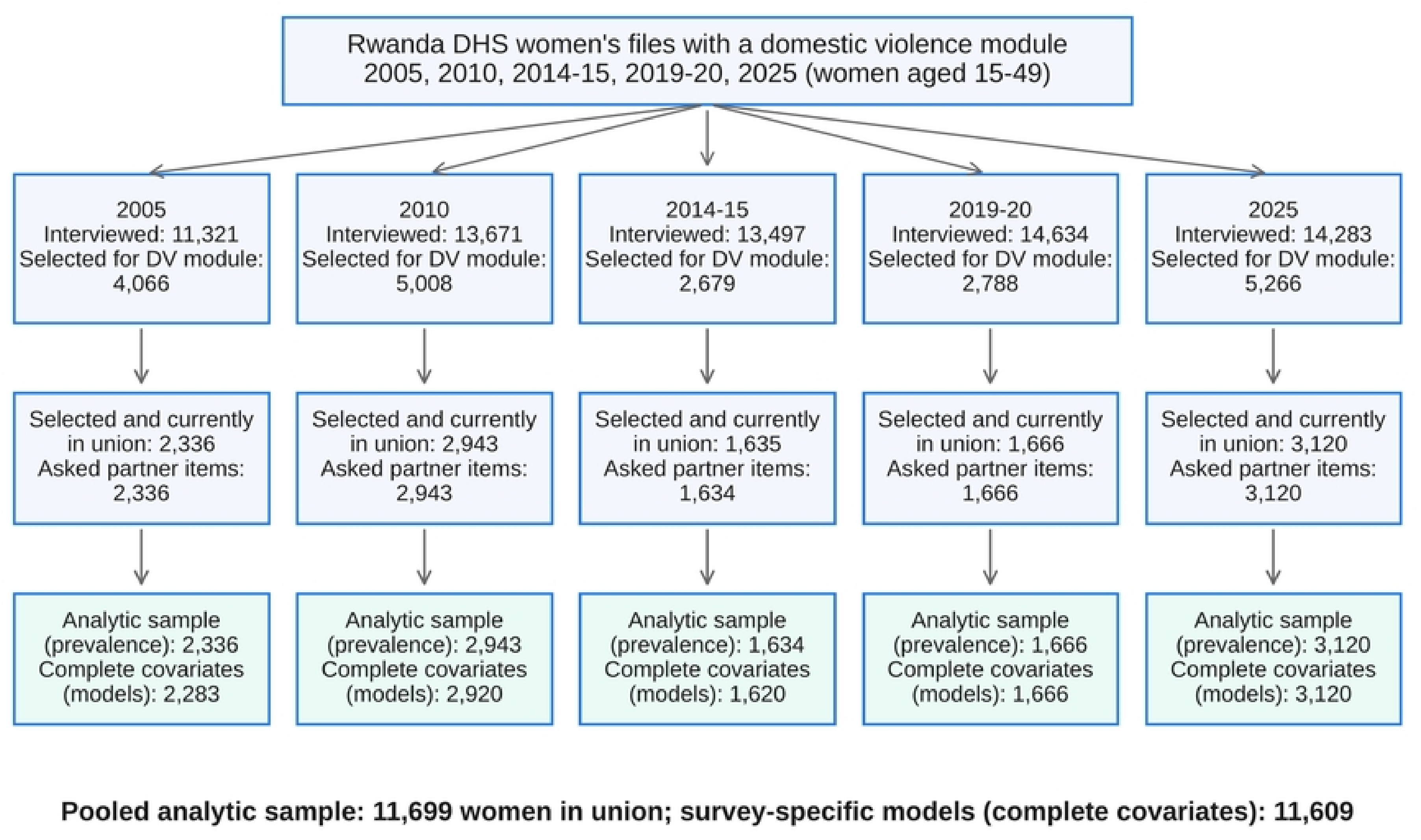
Selection of the study population, Rwanda DHS 2005–2025. DV: domestic violence. Women were selected for the domestic violence module at random (one per selected household). Complete covariates refers to the survey-specific determinants models.

### Outcomes

The main outcome was physical or sexual IPV in the past 12 months, the main DHS indicator and the measure used in WHO global estimates [2]. Physical IPV was defined as the partner having pushed, shaken or thrown something at the woman; slapped her; twisted her arm or pulled her hair; punched her or hit her with something that could hurt; kicked, dragged or beaten her; tried to choke or burn her on purpose; or threatened or attacked her with a knife, gun or other weapon. Sexual IPV was defined as the partner physically forcing her to have sexual intercourse or to perform other sexual acts she did not want, using the items asked in each round. Past-12-month violence was coded as an act that happened “often” or “sometimes” in the 12 months before the survey (in 2005, one or more times in that period) and, following the DHS definition used from 2014–15 onwards, also included violence by a previous partner in the past 12 months [42].

Secondary outcomes were ever-experienced physical or sexual IPV (by the current or most recent partner); emotional IPV (the partner said or did something to humiliate her, threatened to hurt or harm her or someone close to her, or insulted her or made her feel bad about herself; the 2005 questionnaire contained only the first two items and the 2010 questionnaire contained none); any physical, sexual or emotional IPV; and controlling behaviours. Five controlling behaviours were asked in 2005, 2014–15, 2019–20 and 2025: being jealous or angry if she talks to other men, frequently accusing her of being unfaithful, not permitting her to meet female friends, limiting her contact with her family, and insisting on knowing where she is at all times. We report any and three or more of these behaviours.

Help-seeking was measured among women in union who had ever experienced physical or sexual IPV. Women were asked whether they had ever tried to seek help to stop the violence and, if so, from whom. These questions refer to any physical or sexual violence the woman experienced, not only violence by a partner. Sources were grouped as own family or the partner’s family; friends or neighbours; local leaders (listed only in 2014–15 and 2019–20); religious leaders; police; and lawyers, health workers or social services. Police, lawyers, health workers and social services were grouped as formal sources. In 2005, women who never sought help were asked for the main reason.

### Explanatory variables

Explanatory variables were chosen from the ecological framework [13] and previous studies [15–17]. Individual variables were the woman’s age (15–24, 25–34, 35–49 years), education (none, primary, secondary or higher), number of living children (0, 1–2, 3–4, 5 or more), age at first union (<18, ≥18 years), being in union more than once, weekly exposure to newspaper, radio or television, current employment, justification of wife-beating for at least one of five reasons (going out without telling him, neglecting the children, arguing with him, refusing sex, burning the food), and whether her father ever beat her mother (no, yes, don’t know). Partner and relationship variables were partner’s education, the woman’s report of her partner’s alcohol use (does not drink; drinks but is never drunk; drunk sometimes; drunk often), spousal age gap (partner younger; older by 0–4, 5–9, 10 or more years), union type (married, living together), polygyny (co-wives reported) and participation in household decisions (the number, out of three, of decisions about her own health care, large household purchases and visits to her family that she makes alone or jointly). Household and area variables were the wealth quintile, female headship, urban or rural residence, province and religion (Catholic, Protestant or other Christian, other or none). Two community variables were computed for each cluster from all women interviewed in the cluster: the proportion in the two poorest wealth quintiles and the proportion justifying wife-beating, each split at its survey-specific median.

Not all variables were collected in all rounds. Father beating mother and partner alcohol use were not asked in 2010, and current employment is not available in the 2025 data file. We therefore defined a CORE set of covariates available in all five surveys and a FULL set that adds father beating mother and partner alcohol use; employment was added where available.

### Statistical analysis

All estimates used the domestic violence weights and accounted for clustering and stratification by Taylor linearisation. Confidence intervals (CI) for proportions were computed on the logit scale. Changes between surveys were tested with z-tests for independent samples. Differences in prevalence between subgroups were assessed with design-adjusted Wald tests.

For each survey we fitted survey-weighted logistic regression models of past-12-month physical or sexual IPV, reporting crude (cOR) and adjusted odds ratios (aOR) with 95% CI and a Wald test for each variable. The 2025 survey, the most recent, was the main survey for determinants. Model diagnostics included variance inflation factors, the area under the receiver operating characteristic curve (AUC), Nagelkerke R² and the Archer–Lemeshow goodness-of-fit test for survey data [44].

To assess trends net of population change, we pooled the five surveys and fitted logistic models with survey indicators: a crude model (P0), a model with the CORE covariates (P1, all five surveys) and a model with the FULL covariates excluding 2010 (P2). Predicted prevalence by survey was obtained from P1 by marginal standardisation to the pooled covariate distribution. We tested whether the associations of residence, education, wealth, age and justification of wife-beating changed over time with Wald tests for survey-by-covariate interactions in P1.

To quantify the role of communities, we fitted two-level random-intercept logistic models (women nested in clusters) for 2025: an empty model (M0), a model with individual, partner and household variables (M1), a model with the two community variables (M2) and a full model (M3). Models were estimated by maximum likelihood with 30-point Gauss–Hermite quadrature. We report the intraclass correlation (ICC) on the latent scale, the median odds ratio (MOR) and the proportional change in cluster variance (PCV) [45,46]. Because sampling weights varied within clusters, the full model was refitted by weighted pseudo-likelihood with level-1 and level-2 weights scaled following Carle [47,48]. Empty models were also fitted for each survey.

We used multivariate decomposition for non-linear models [49,50] to split the change in IPV between two surveys into a part due to differences in the distribution of characteristics (composition or endowments) and a part due to differences in their associations with IPV (effects or coefficients). Three comparisons were made: 2005 to 2025 and 2014–15 to 2025 with the FULL covariates, and 2010 to 2025 with the CORE covariates. Standard errors were obtained from 300 stratified cluster bootstrap replicates; replicates in which a model failed to converge were discarded and the number retained is reported.

Help-seeking was described by survey. Its determinants were assessed in a pooled survey logistic model for 2014–15, 2019–20 and 2025, the three most recent rounds, which used similar lists of sources, including survey, age, education, wealth, residence, union type, the type of IPV experienced (physical only, sexual only, both) and whether IPV occurred in the past 12 months. We projected past-12-month physical or sexual IPV to 2050 on the logit scale with time measured as the mean interview date of each survey. The main model (M1b) was a linear trend meta-regression with a restricted maximum likelihood (REML) estimate of between-survey variance, fitted to the four surveys other than 2010 because the 2010 estimate was an outlier.

Alternative models were the same trend fitted to all five surveys (M1) and a random walk with drift (M2). We report medians and 95% prediction intervals (PI).

Sensitivity analyses for the 2025 determinants model were: restricting to interviews with no third person present (SA1); an outcome built from items asked identically in every round (SA2); unweighted estimation (SA3); and removal of partner variables (SA4). For trends we fitted the pooled model to 2014–15 to 2025 only (SA5) and the pooled model with the harmonised outcome (SA6), in addition to model P2, which excludes 2010. The same 2025 model was fitted for the secondary outcomes.

Missing covariate values affected at most 2.3% of women in any survey (S2 Table), so models used complete cases. All tests were two-sided with α=0.05. Analyses were done in Python 3.13 (pandas 3.0, NumPy 2.5, SciPy 1.18, statsmodels 0.15, pyreadstat 1.3) with purpose-written functions for design-based estimation, multilevel models and decomposition. Reporting follows the STROBE guidelines for cross-sectional studies [51] (S1 Checklist).

### Ethics statement

This study is a secondary analysis of publicly available, anonymised data from the 2005, 2010, 2014–15, 2019–20 and 2025 Rwanda Demographic and Health Surveys. The survey protocols were approved by the Rwanda National Ethics Committee and reviewed by the ICF Institutional Review Board, which approves all standard DHS procedures and questionnaires. Informed consent was obtained from every respondent before interview, and the domestic violence module was administered in private to one randomly selected woman per household, following WHO ethical and safety recommendations for research on violence against women. The data contain no personal identifiers. Permission to use the data was granted by The DHS Program (ICF). No further ethical approval was required for this analysis.

## Results

### Characteristics of the study population

The analysis included 11,699 women in union (Table 1). The population changed markedly over two decades. The share with no education fell from 29.5% in 2005 to 7.7% in 2025 and the share with secondary or higher education rose from 8.3% to 30.2%. The share living in urban areas rose from 12.5% to 29.7%, first union before age 18 fell from 20.8% to 9.5%, and justification of wife-beating fell from 46.9% to 28.0%. The share of women whose partner did not drink alcohol rose from 28.6% to 52.7%, while 11.8% reported in 2025 that their partner was often drunk. About one in three women reported that her father beat her mother.

**Table 1.** Characteristics of women in union selected for the domestic violence module, Rwanda DHS 2005–2025 (weighted %).

| **Characteristic** | **2005** | **2010** | **2014-15** | **2019-20** | **2025** |
|---|---|---|---|---|---|
| Women in union (unweighted n) | 2,336 | 2,943 | 1,634 | 1,666 | 3,120 |
| **Age (years)** |  |  |  |  |  |
| 15-24 | 17.6 | 15.8 | 15.5 | 11.4 | 12.4 |
| 25-34 | 43.8 | 45.8 | 46.3 | 40.4 | 37.8 |
| 35-49 | 38.6 | 38.4 | 38.2 | 48.2 | 49.9 |
| **Education** |  |  |  |  |  |
| None | 29.5 | 19.4 | 15.7 | 12.7 | 7.7 |
| Primary | 62.2 | 70.7 | 71.8 | 62.8 | 62.1 |
| Secondary+ | 8.3 | 9.9 | 12.5 | 24.4 | 30.2 |
| **Wealth quintile** |  |  |  |  |  |
| Poorest | 21.1 | 19.0 | 18.1 | 18.6 | 20.1 |
| Poorer | 21.8 | 20.3 | 20.4 | 18.9 | 20.3 |
| Middle | 19.6 | 20.8 | 21.1 | 18.9 | 19.7 |
| Richer | 21.5 | 21.3 | 19.2 | 22.4 | 20.2 |
| Richest | 16.0 | 18.7 | 21.3 | 21.2 | 19.7 |
| **Residence** |  |  |  |  |  |
| Urban | 12.5 | 12.9 | 17.9 | 16.9 | 29.7 |
| Rural | 87.5 | 87.1 | 82.1 | 83.1 | 70.3 |
| **Province** |  |  |  |  |  |
| Kigali City | 6.4 | 9.8 | 12.3 | 14.1 | 13.8 |
| South | 26.4 | 22.9 | 23.3 | 21.5 | 21.8 |
| West | 26.2 | 24.5 | 21.2 | 21.6 | 20.5 |
| North | 19.3 | 16.7 | 16.8 | 15.8 | 15.2 |
| East | 21.7 | 26.1 | 26.3 | 27.0 | 28.8 |
| **Religion** |  |  |  |  |  |
| Catholic | 48.8 | 41.2 | 39.0 | 36.3 | 36.8 |
| Protestant/other Christian | 48.4 | 55.5 | 58.1 | 61.2 | 60.7 |
| Other/none | 2.8 | 3.3 | 2.9 | 2.5 | 2.5 |
| **Living children** |  |  |  |  |  |
| 0 | 5.8 | 6.4 | 4.9 | 5.9 | 5.0 |
| 1-2 | 33.5 | 35.5 | 41.5 | 36.1 | 42.5 |
| 3-4 | 32.0 | 30.4 | 30.7 | 36.1 | 33.4 |
| 5+ | 28.6 | 27.7 | 22.9 | 21.9 | 19.1 |
| **Union type** |  |  |  |  |  |
| Married | 59.5 | 68.1 | 65.4 | 62.9 | 57.6 |
| Living together | 40.5 | 31.9 | 34.6 | 37.1 | 42.4 |
| **Age at first union** |  |  |  |  |  |
| <18 | 20.8 | 19.0 | 14.6 | 9.9 | 9.5 |
| 18+ | 79.2 | 81.0 | 85.4 | 90.1 | 90.5 |
| In union more than once | 15.5 | 11.6 | 9.9 | 9.5 | 7.3 |
| Weekly exposure to newspaper, radio or TV | 56.9 | 71.9 | 64.8 | 64.0 | 64.4 |
| Justifies wife-beating for at least one reason | 46.9 | 56.8 | 37.5 | 49.2 | 28.0 |
| **Her father beat her mother** |  |  |  |  |  |
| No | 64.9 | NA | 56.7 | 58.4 | 57.3 |
| Yes | 31.5 | NA | 38.5 | 35.6 | 35.0 |
| Don't know | 3.5 | NA | 4.8 | 6.0 | 7.7 |
| **Partner's alcohol use** |  |  |  |  |  |
| Does not drink | 28.6 | NA | 36.9 | 39.7 | 52.7 |
| Drinks, never drunk | 14.6 | NA | 14.3 | 14.8 | 9.0 |
| Drunk sometimes | 43.8 | NA | 36.1 | 36.8 | 26.5 |
| Drunk often | 13.0 | NA | 12.8 | 8.7 | 11.8 |
| **Partner's education** |  |  |  |  |  |
| None | 26.1 | 19.3 | 15.5 | 13.1 | 9.3 |
| Primary | 60.6 | 68.2 | 71.3 | 67.8 | 64.6 |
| Secondary+ | 11.8 | 12.1 | 12.9 | 18.4 | 25.4 |
| Don't know | 1.5 | 0.4 | 0.2 | 0.7 | 0.6 |
| **Spousal age gap** |  |  |  |  |  |
| Partner younger | 23.6 | 26.2 | 25.8 | 27.3 | 43.3 |
| Partner older by 0-4 years | 40.0 | 39.7 | 42.3 | 37.2 | 33.1 |
| Partner older by 5-9 years | 19.8 | 20.6 | 19.9 | 23.4 | 14.7 |
| Partner older by 10+ years | 16.6 | 13.5 | 12.0 | 12.1 | 8.9 |
| Polygynous union | 4.0 | 3.6 | 2.9 | 3.6 | 3.8 |
| **Participates in household decisions (of 3)** |  |  |  |  |  |
| None | 18.8 | 11.1 | 6.8 | 6.5 | 6.1 |
| 1-2 | 34.2 | 30.8 | 27.4 | 26.3 | 31.8 |
| All 3 | 47.1 | 58.1 | 65.8 | 67.2 | 62.2 |
| Currently working | 67.5 | 79.8 | 85.4 | 78.2 | NA |

Percentages are weighted with the domestic violence weight; n is unweighted. NA: not asked or not available in the data file. Percentages within a variable may not sum to 100 because of missing values and rounding.

### Trends in IPV

Past-12-month physical or sexual IPV was 23.4% (95% CI 21.5–25.4) in 2005, 47.9% (95% CI 45.9–49.9) in 2010, 21.4% (95% CI 19.1–23.9) in 2014–15, 24.5% (95% CI 22.2–27.1) in 2019–20 and 24.7% (95% CI 22.9–26.5) in 2025 (Table 2, Fig 2). The 2010 estimate was about twice as high as all other rounds. Over the whole period there was no decline: the change from 2005 to 2025 was +1.3 percentage points (pp; 95% CI −1.4 to +3.9; p=0.348), and from 2014–15 to 2025 prevalence increased by 3.2 pp (95% CI +0.2 to +6.3; p=0.035). Physical IPV followed the same pattern, while past-12-month sexual IPV stayed between 8.7% and 13.5%.

**Fig 2.**
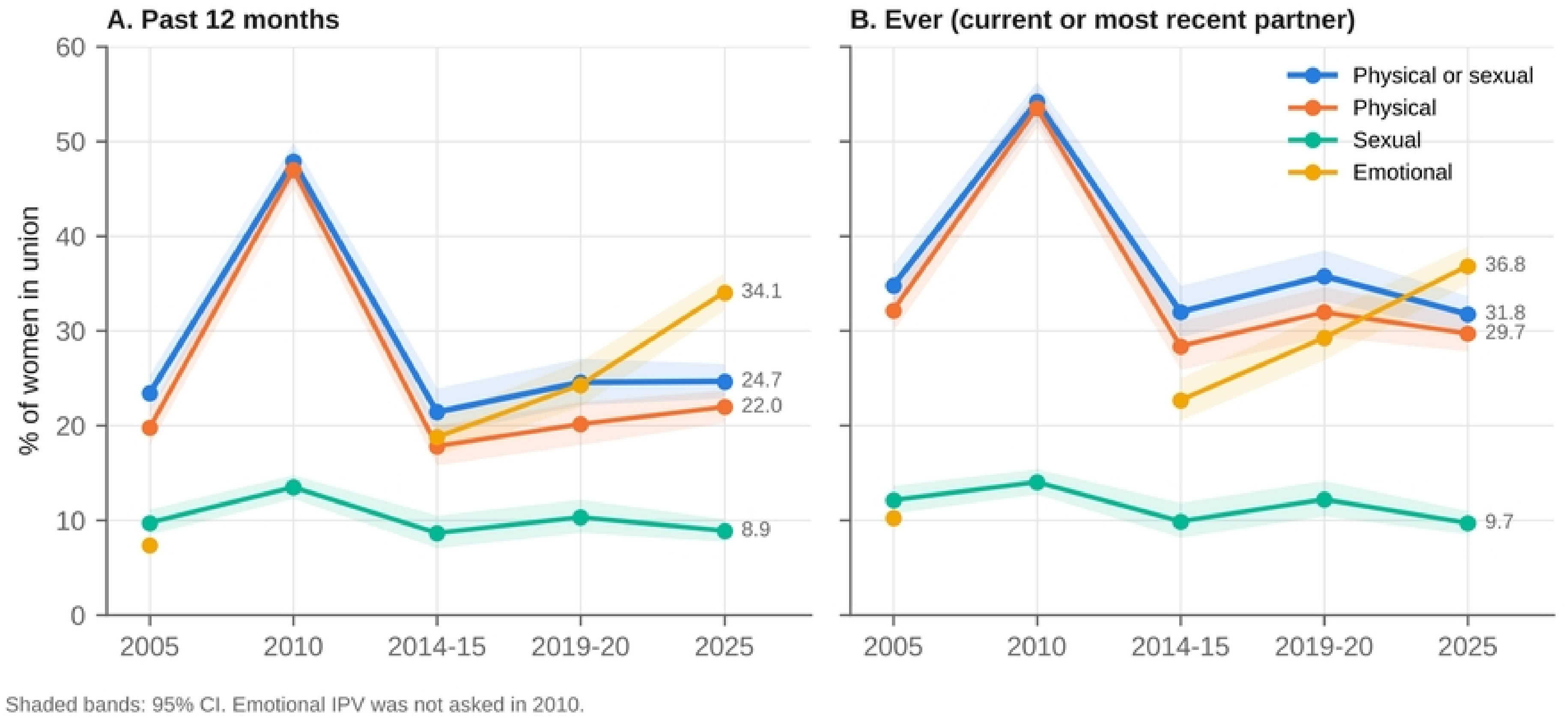
Trends in intimate partner violence among women in union, Rwanda, 2005–2025. (A) Past 12 months; (B) ever, by the current or most recent partner. Weighted estimates; shaded bands are 95% confidence intervals. Emotional IPV was not asked in 2010.

**Table 2.** Prevalence of intimate partner violence and controlling behaviours among women in union, Rwanda DHS 2005–2025, % (95% CI).

| **Indicator** | **2005** | **2010** | **2014-15** | **2019-20** | **2025** | **Change 2005 to 2025, pp (95% CI)** | **Change 2014-15 to 2025, pp (95% CI)** |
|---|---|---|---|---|---|---|---|
| **Past 12 months** |  |  |  |  |  |  |  |
| Physical or sexual IPV (main outcome) | 23.4 (21.5-25.4) | 47.9 (45.9-49.9) | 21.4 (19.1-23.9) | 24.5 (22.2-27.1) | 24.7 (22.9-26.5) | +1.3 (-1.4 to +3.9); p=0.348 | +3.2 (+0.2 to +6.3); p=0.035 |
| Physical IPV | 19.8 (18.0-21.7) | 47.0 (45.0-49.0) | 17.8 (15.8-20.0) | 20.1 (18.0-22.5) | 22.0 (20.3-23.7) | +2.2 (-0.3 to +4.7); p=0.085 | +4.1 (+1.4 to +6.8); p=0.003 |
| Sexual IPV | 9.7 (8.5-11.2) | 13.5 (12.3-14.8) | 8.7 (7.1-10.5) | 10.3 (8.7-12.2) | 8.9 (7.8-10.1) | -0.9 (-2.6 to +0.9); p=0.344 | +0.2 (-1.8 to +2.3); p=0.823 |
| Emotional IPV | 7.3 (6.3-8.6) | NA | 18.8 (16.8-20.9) | 24.3 (22.0-26.8) | 34.1 (32.1-36.0) | +26.7 (+24.5 to +29.0); p<0.001 | +15.3 (+12.5 to +18.1); p<0.001 |
| Physical, sexual or emotional IPV | 24.4 (22.5-26.5) | NA | 27.7 (25.1-30.4) | 31.4 (28.8-34.1) | 38.4 (36.4-40.5) | +14.0 (+11.1 to +16.9); p<0.001 | +10.8 (+7.4 to +14.1); p<0.001 |
| **Ever (current or most recent partner)** |  |  |  |  |  |  |  |
| Physical or sexual IPV | 34.8 (32.6-37.0) | 54.2 (52.1-56.2) | 32.0 (29.3-34.8) | 35.8 (33.1-38.5) | 31.8 (29.9-33.7) | -3.0 (-5.9 to -0.1); p=0.042 | -0.2 (-3.6 to +3.1); p=0.885 |
| Physical IPV | 32.2 (30.0-34.4) | 53.5 (51.4-55.5) | 28.4 (25.9-31.0) | 32.0 (29.4-34.6) | 29.7 (27.8-31.6) | -2.5 (-5.4 to +0.5); p=0.098 | +1.3 (-1.9 to +4.5); p=0.415 |
| Sexual IPV | 12.1 (10.7-13.7) | 14.0 (12.7-15.4) | 9.9 (8.2-11.9) | 12.2 (10.4-14.2) | 9.7 (8.6-11.0) | -2.4 (-4.3 to -0.5); p=0.013 | -0.2 (-2.4 to +2.0); p=0.872 |
| Emotional IPV | 10.3 (8.9-11.7) | NA | 22.7 (20.5-25.0) | 29.3 (26.9-31.8) | 36.8 (34.9-38.9) | +26.6 (+24.2 to +29.0); p<0.001 | +14.2 (+11.2 to +17.2); p<0.001 |
| Physical, sexual or emotional IPV | 35.9 (33.6-38.2) | NA | 37.6 (34.8-40.4) | 41.4 (38.6-44.1) | 43.8 (41.6-45.9) | +7.9 (+4.8 to +11.0); p<0.001 | +6.2 (+2.7 to +9.7); p<0.001 |
| **Partner's controlling behaviours** |  |  |  |  |  |  |  |
| Any of 5 controlling behaviours | 49.9 (47.6-52.3) | NA | 42.7 (39.9-45.6) | 49.5 (46.6-52.3) | 47.1 (45.0-49.2) | -2.9 (-6.0 to +0.3); p=0.076 | +4.3 (+0.8 to +7.9); p=0.016 |
| Three or more controlling behaviours | 13.1 (11.6-14.7) | NA | 13.8 (12.1-15.7) | 15.2 (13.2-17.4) | 17.9 (16.4-19.5) | +4.8 (+2.6 to +7.0); p<0.001 | +4.1 (+1.7 to +6.5); p<0.001 |

Weighted estimates; 95% CI by Taylor linearisation on the logit scale. Changes are in percentage points (pp) with z-tests for independent samples. Emotional IPV in 2005 was based on two items. NA: not asked.

Emotional IPV increased steadily, from 7.3% in 2005 to 18.8% in 2014–15, 24.3% in 2019–20 and 34.1% in 2025 (+26.7 pp; 95% CI +24.5 to +29.0; p<0.001); part of the increase from 2005 may reflect the extra emotional item asked from 2014–15. The share of women reporting three or more controlling behaviours rose from 13.1% to 17.9% (+4.8 pp; 95% CI +2.6 to +7.0; p<0.001). Lifetime physical or sexual IPV by the current or most recent partner fell slightly, from 34.8% to 31.8% (−3.0 pp; 95% CI −5.9 to −0.1; p=0.042).

Inequalities in IPV widened over time (Fig 3, S3 Table). In 2005, past-12-month IPV differed little by wealth (24.0% in the poorest and 18.8% in the richest quintile; p=0.193). By 2025 it was 35.9% in the poorest and 11.0% in the richest quintile (p<0.001). Rural women had higher prevalence than urban women in every survey, with a wider gap from 2014–15 (26.6% versus 20.0% in 2025), and women with secondary or higher education had the lowest prevalence in every round. Differences by age were small. Provincial trends are shown in S1 Fig.

**Fig 3.**
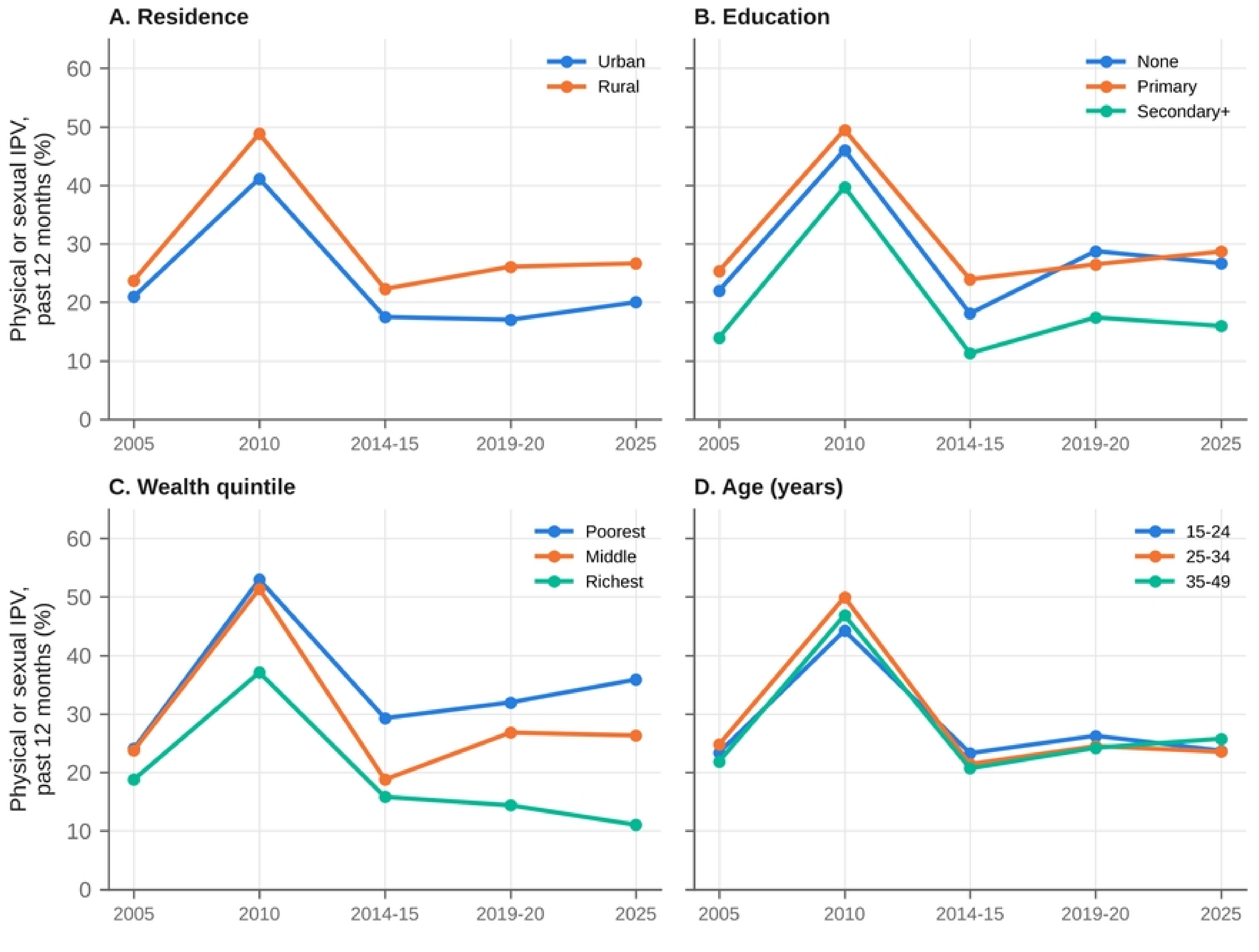
Past-12-month physical or sexual IPV by residence, education, wealth and age, women in union, Rwanda, 2005–2025. Weighted estimates. For wealth, the poorest, middle and richest quintiles are shown; all quintiles are in S3 Table.

### Determinants of IPV in 2025

In the adjusted 2025 model (n=3,120; Table 3, Fig 4), the strongest factor was the partner’s alcohol use. Compared with women whose partner did not drink, the odds of IPV were six times higher when the partner was sometimes drunk (aOR 6.32, 95% CI 4.86–8.23) and more than twenty times higher when he was often drunk (aOR 22.24, 95% CI 15.25–32.43). Other factors associated with higher odds were polygyny (aOR 2.37, 95% CI 1.28–4.41), participating in none (aOR 2.33, 95% CI 1.56–3.48) or only one or two (aOR 1.74, 95% CI 1.37–2.20) of three household decisions, living together rather than being married (aOR 1.44, 95% CI 1.10–1.88), witnessing violence against her mother (aOR 1.34, 95% CI 1.05–1.70) and justifying wife-beating (aOR 1.32, 95% CI 1.03–1.69). Women in the richest quintile (aOR 0.47, 95% CI 0.29–0.75), women in the North province (aOR 0.62, 95% CI 0.38–0.99) and women whose partner was 5–9 years older (aOR 0.59, 95% CI 0.40–0.87) had lower odds. Secondary education (cOR 0.52, 95% CI 0.37–0.73), rural residence and the partner’s education were associated with IPV only in crude analyses. The model discriminated well (AUC 0.844; Nagelkerke R² 0.388), although the Archer–Lemeshow test indicated some lack of fit (F=2.12; p=0.022); the largest variance inflation factor was 5.93 (S2 Table).

**Fig 4.**
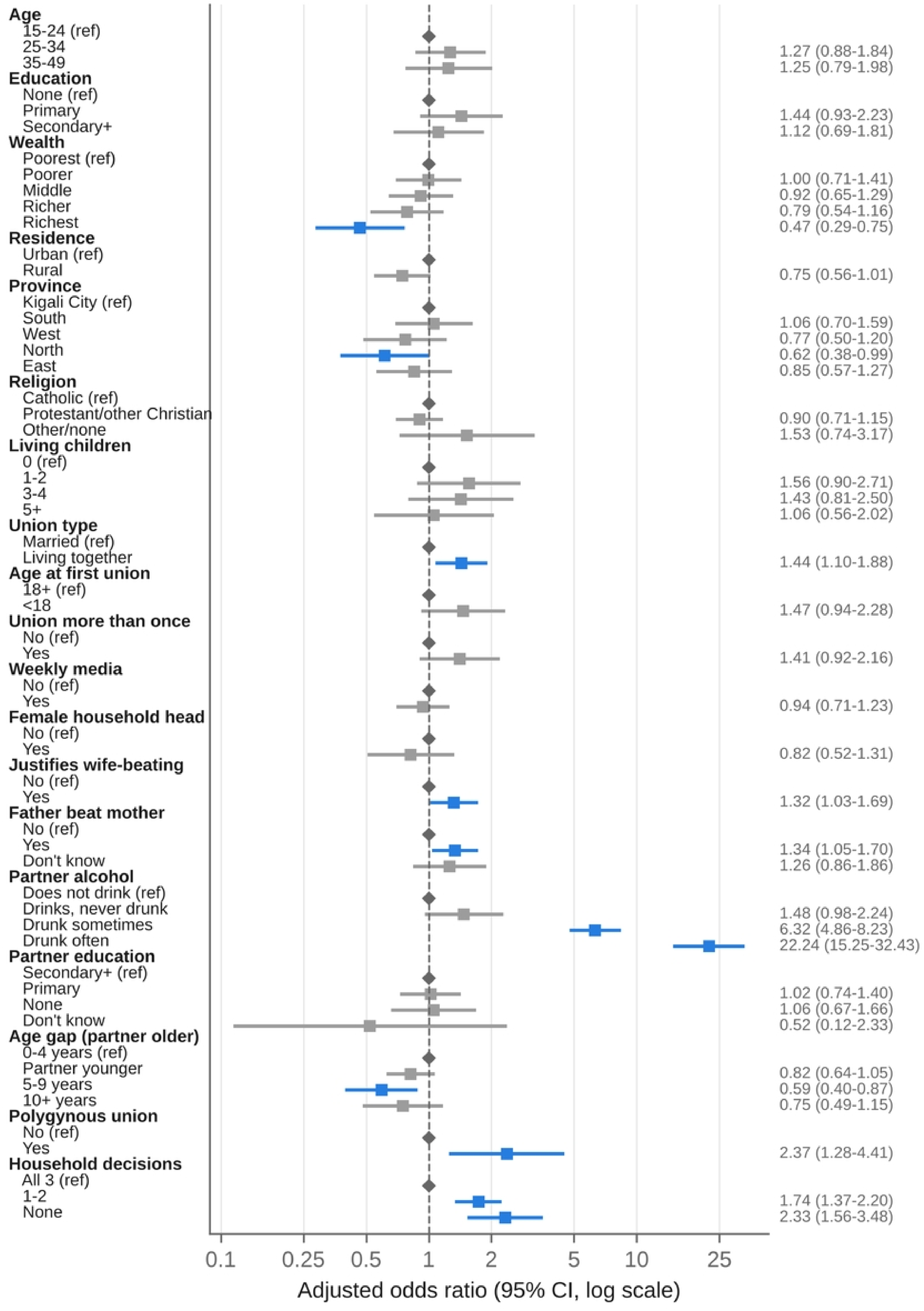
Adjusted odds ratios for past-12-month physical or sexual IPV, women in union, Rwanda DHS 2025. Survey-weighted logistic regression, n=3,120. Horizontal lines are 95% confidence intervals; log scale. All variables shown were entered simultaneously.

**Table 3.** Crude and adjusted odds ratios for past-12-month physical or sexual IPV among women in union, Rwanda DHS 2025.

| **Characteristic** | **Crude OR (95% CI)** | **Adjusted OR (95% CI)** | **p (variable)** |
|---|---|---|---|
| **Age (years)** |  |  | **0.433** |
| 15-24 (ref) | 1 | 1 |  |
| 25-34 | 0.99 (0.74-1.32) | 1.27 (0.88-1.84) |  |
| 35-49 | 1.12 (0.85-1.47) | 1.25 (0.79-1.98) |  |
| **Education** |  |  | **0.082** |
| None (ref) | 1 | 1 |  |
| Primary | 1.11 (0.80-1.53) | 1.44 (0.93-2.23) |  |
| Secondary+ | 0.52 (0.37-0.73) | 1.12 (0.69-1.81) |  |
| **Wealth quintile** |  |  | **0.018** |
| Poorest (ref) | 1 | 1 |  |
| Poorer | 0.72 (0.56-0.93) | 1.00 (0.71-1.41) |  |
| Middle | 0.64 (0.49-0.83) | 0.92 (0.65-1.29) |  |
| Richer | 0.48 (0.36-0.63) | 0.79 (0.54-1.16) |  |
| Richest | 0.22 (0.16-0.31) | 0.47 (0.29-0.75) |  |
| **Residence** |  |  | **0.055** |
| Urban (ref) | 1 | 1 |  |
| Rural | 1.45 (1.15-1.84) | 0.75 (0.56-1.01) |  |
| **Province** |  |  | **0.036** |
| Kigali City (ref) | 1 | 1 |  |
| South | 1.61 (1.10-2.35) | 1.06 (0.70-1.59) |  |
| West | 1.01 (0.68-1.51) | 0.77 (0.50-1.20) |  |
| North | 1.03 (0.67-1.58) | 0.62 (0.38-0.99) |  |
| East | 1.60 (1.09-2.34) | 0.85 (0.57-1.27) |  |
| **Religion** |  |  | **0.262** |
| Catholic (ref) | 1 | 1 |  |
| Protestant/other Christian | 0.76 (0.62-0.92) | 0.90 (0.71-1.15) |  |
| Other/none | 1.00 (0.58-1.73) | 1.53 (0.74-3.17) |  |
| **Living children** |  |  | **0.149** |
| 0 (ref) | 1 | 1 |  |
| 1-2 | 2.01 (1.22-3.31) | 1.56 (0.90-2.71) |  |
| 3-4 | 2.42 (1.48-3.96) | 1.43 (0.81-2.50) |  |
| 5+ | 2.12 (1.26-3.57) | 1.06 (0.56-2.02) |  |
| **Union type** |  |  | **0.009** |
| Married (ref) | 1 | 1 |  |
| Living together | 1.73 (1.43-2.08) | 1.44 (1.10-1.88) |  |
| **Age at first union** |  |  | **0.091** |
| 18+ (ref) | 1 | 1 |  |
| <18 | 1.72 (1.28-2.30) | 1.47 (0.94-2.28) |  |
| **In union more than once** |  |  | **0.113** |
| No (ref) | 1 | 1 |  |
| Yes | 2.50 (1.84-3.39) | 1.41 (0.92-2.16) |  |
| **Weekly exposure to newspaper, radio or TV** |  |  | **0.643** |
| No (ref) | 1 | 1 |  |
| Yes | 0.66 (0.54-0.80) | 0.94 (0.71-1.23) |  |
| **Female household head** |  |  | **0.404** |
| No (ref) | 1 | 1 |  |
| Yes | 1.20 (0.83-1.72) | 0.82 (0.52-1.31) |  |
| **Justifies wife-beating for at least one reason** |  |  | **0.027** |
| No (ref) | 1 | 1 |  |
| Yes | 1.84 (1.51-2.24) | 1.32 (1.03-1.69) |  |
| **Her father beat her mother** |  |  | **0.047** |
| No (ref) | 1 | 1 |  |
| Yes | 1.90 (1.57-2.31) | 1.34 (1.05-1.70) |  |
| Don't know | 1.51 (1.07-2.13) | 1.26 (0.86-1.86) |  |
| **Partner's alcohol use** |  |  | **<0.001** |
| Does not drink (ref) | 1 | 1 |  |
| Drinks, never drunk | 1.57 (1.06-2.32) | 1.48 (0.98-2.24) |  |
| Drunk sometimes | 7.46 (5.85-9.52) | 6.32 (4.86-8.23) |  |
| Drunk often | 26.50 (19.30-36.38) | 22.24 (15.25-32.43) |  |
| **Partner's education** |  |  | **0.844** |
| Secondary+ (ref) | 1 | 1 |  |
| Primary | 1.81 (1.44-2.28) | 1.02 (0.74-1.40) |  |
| None | 2.30 (1.64-3.23) | 1.06 (0.67-1.66) |  |
| Don't know | 1.46 (0.42-5.10) | 0.52 (0.12-2.33) |  |
| **Spousal age gap** |  |  | **0.053** |
| Partner older by 0-4 years (ref) | 1 | 1 |  |
| Partner younger | 0.90 (0.73-1.10) | 0.82 (0.64-1.05) |  |
| Partner older by 5-9 years | 0.72 (0.53-0.97) | 0.59 (0.40-0.87) |  |
| Partner older by 10+ years | 1.13 (0.81-1.58) | 0.75 (0.49-1.15) |  |
| **Polygynous union** |  |  | **0.006** |
| No (ref) | 1 | 1 |  |
| Yes | 3.00 (1.93-4.66) | 2.37 (1.28-4.41) |  |
| **Participates in household decisions (of 3)** |  |  | **<0.001** |
| All 3 (ref) | 1 | 1 |  |
| 1-2 | 2.02 (1.66-2.46) | 1.74 (1.37-2.20) |  |
| None | 2.65 (1.87-3.76) | 2.33 (1.56-3.48) |  |

Survey-weighted logistic regression, n=3,120. The adjusted model includes all variables shown. p: design-adjusted Wald test for the variable. OR: odds ratio; CI: confidence interval; ref: reference category.

Several associations were consistent across surveys (S4 Table). A partner who was often drunk was associated with IPV in all four rounds that asked about alcohol, with aORs of 8.01 in 2005, 10.60 in 2014–15, 8.23 in 2019–20 and 22.24 in 2025. Witnessing violence against her mother was associated with IPV in every round in which it was asked. Limited participation in household decisions (at least one category) was associated with IPV in every round from 2010, but not in 2005 (aOR 1.15, 95% CI 0.83–1.59), and female household headship was associated with lower odds in 2005 and 2010.

### Trends net of population change

In the pooled model with CORE covariates, the odds of IPV relative to 2005 were higher in 2010 (aOR 3.60, 95% CI 3.11–4.16), similar in 2014–15 (aOR 1.09, 95% CI 0.90–1.32) and higher in 2019–20 (aOR 1.31, 95% CI 1.09–1.56) and 2025 (aOR 1.31, 95% CI 1.12–1.54) (Table 4, S5 Table, S2 Fig). Standardised to the pooled population, prevalence was 21.2% in 2005 and 25.8% in 2025, so the absence of a decline in crude prevalence hides a rise once changes in education, wealth, decision-making, norms and other characteristics are taken into account. The model with the FULL covariates, excluding 2010, gave a similar result for 2025 (aOR 1.52, 95% CI 1.27–1.83). The association of justifying wife-beating with IPV changed over time (interaction p=0.027); interactions with wealth (p=0.069), education (p=0.233), residence (p=0.887) and age (p=0.785) were not statistically significant.

**Table 4.** Pooled survey effects, adjusted prevalence, between-cluster variation and decomposition of change in past-12-month physical or sexual IPV among women in union, Rwanda DHS 2005–2025.

|  |  |  |  |
|---|---|---|---|
| **A. Pooled survey-effect models (reference 2005)** |  |  |  |
|  | Crude OR (95% CI) | Adjusted OR, core model (95% CI) | Adjusted OR, excluding 2010, full model (95% CI) |
| 2010 | 3.01 (2.63-3.44) | 3.60 (3.11-4.16) | NA (excluded) |
| 2014-15 | 0.89 (0.75-1.07) | 1.09 (0.90-1.32) | 1.03 (0.84-1.28) |
| 2019-20 | 1.07 (0.90-1.26) | 1.31 (1.09-1.56) | 1.49 (1.21-1.82) |
| 2025 | 1.07 (0.93-1.24) | 1.31 (1.12-1.54) | 1.52 (1.27-1.83) |
| **B. Adjusted prevalence (core model, standardised to pooled covariates), %** |  |  |  |
| 2005 | 21.2 (19.4-23.1) |  |  |
| 2010 | 47.0 (45.1-49.0) |  |  |
| 2014-15 | 22.6 (20.2-25.1) |  |  |
| 2019-20 | 25.7 (23.3-28.1) |  |  |
| 2025 | 25.8 (24.0-27.7) |  |  |
| **C. Between-cluster variation (empty multilevel model)** | **Cluster variance** | **ICC** | **MOR (95% CI)** |
| 2005 | 0.093 | 0.027 | 1.34 (1.13-1.96) |
| 2010 | 0.340 | 0.094 | 1.74 (1.56-2.00) |
| 2014-15 | 0.419 | 0.113 | 1.85 (1.50-2.55) |
| 2019-20 | 0.228 | 0.065 | 1.58 (1.29-2.26) |
| 2025 | 0.246 | 0.070 | 1.61 (1.41-1.92) |
| **D. Multivariate decomposition of change, pp (95% CI)** | **Total change** | **Composition (endowments)** | **Effects (coefficients)** |
| 2005 to 2025 (full covariates) | +1.4 | -6.7 (-9.5 to -3.9) | +8.1 (+4.8 to +11.5) |
| 2014-15 to 2025 (full covariates) | +3.2 | -2.4 (-4.6 to -0.3) | +5.7 (+2.8 to +8.5) |
| 2010 to 2025 (core covariates) | -23.2 | -1.5 (-3.6 to +0.6) | -21.7 (-24.4 to -19.0) |

A: survey-weighted logistic regression with survey indicators; the core model includes covariates available in all surveys, the full model adds father beating mother and partner alcohol use (and employment where available). B: marginal standardisation of the core model. C: empty two-level random-intercept models; ICC on the latent scale; MOR: median odds ratio. D: multivariate decomposition (Yun) with stratified cluster bootstrap CIs.

### Variation between communities

In the empty multilevel model for 2025 (n=3,120 women in 558 clusters), the ICC was 0.070 and the MOR 1.61 (95% CI 1.41–1.92) (Table 4, S6 Table). Individual, partner and household variables explained 63% of the between-cluster variance, the two community variables alone 24%, and the full model 67% (residual MOR 1.31). Community poverty (aOR 1.44, 95% CI 1.19–1.74) and community acceptance of wife-beating (aOR 1.35, 95% CI 1.11–1.63) were associated with IPV in M2, but not after adjustment for individual factors. The cluster-weighted model gave similar estimates. Between-cluster variation was smallest in 2005 (ICC 0.027) and larger in later surveys (ICC 0.065 to 0.113).

### Decomposition of change

Between 2005 and 2025, the total change of +1.4 pp was the sum of two opposite parts (Table 4, S7 Table, S3 Fig). Changes in composition, mainly the fall in the share of partners who got drunk, together with women’s greater participation in household decisions, less justification of wife-beating and fewer early unions, contributed −6.7 pp (95% CI −9.5 to −3.9). This gain was offset by changes in effects of +8.1 pp (95% CI +4.8 to +11.5), driven by the stronger association of IPV with a partner who was sometimes drunk (+11.1 pp; 95% CI +1.2 to +21.0) or often drunk (+3.1 pp; 95% CI +0.1 to +6.1) and with no participation in household decisions (+3.1 pp; 95% CI +0.1 to +6.2). The same pattern held between 2014–15 and 2025 (composition −2.4 pp; 95% CI −4.6 to −0.3; effects +5.7 pp; 95% CI +2.8 to +8.5; 269 of 300 bootstrap replicates converged). The fall from 2010 to 2025 (−23.2 pp) was almost entirely due to effects (−21.7 pp; 95% CI −24.4 to −19.0), consistent with a level shift in the 2010 survey rather than a change in the population.

### Secondary outcomes

The determinants of the secondary outcomes in 2025 were similar to those of the main outcome (S8 Table). A partner who was often drunk was associated with lifetime physical or sexual IPV (aOR 23.06, 95% CI 15.86–33.53), emotional IPV (aOR 21.80, 95% CI 14.70–32.35) and three or more controlling behaviours (aOR 8.55, 95% CI 5.92–12.36). Polygyny and limited decision-making (at least one category) were associated with all four outcomes. A partner 10 or more years older was associated with controlling behaviours (aOR 1.83, 95% CI 1.20–2.77) but not with physical or sexual IPV.

### Help-seeking

Among women in union who had ever experienced physical or sexual IPV, the share who had sought help was 45.5% (95% CI 41.3–49.7) in 2005, 37.9% in 2010, 52.7% in 2014–15, 48.6% in 2019–20 and 47.2% (95% CI 43.5–50.9) in 2025 (Table 5, Fig 5). Women most often turned to their own or their partner’s family and to friends or neighbours. Help from friends or neighbours fell from 34.0% in 2014–15 to 11.0% in 2025, while help from family rose to 21.6%. Formal sources were rarely used: 6.8% of women sought help from police, lawyers, health workers or social services in 2025, and 3.1% from the police. In 2005, the main reasons for not seeking help were that it would be of no use (51.1%), embarrassment (16.0%), that violence is a normal part of life (8.8%) and not wanting to disgrace the family (7.7%).

**Fig 5.**
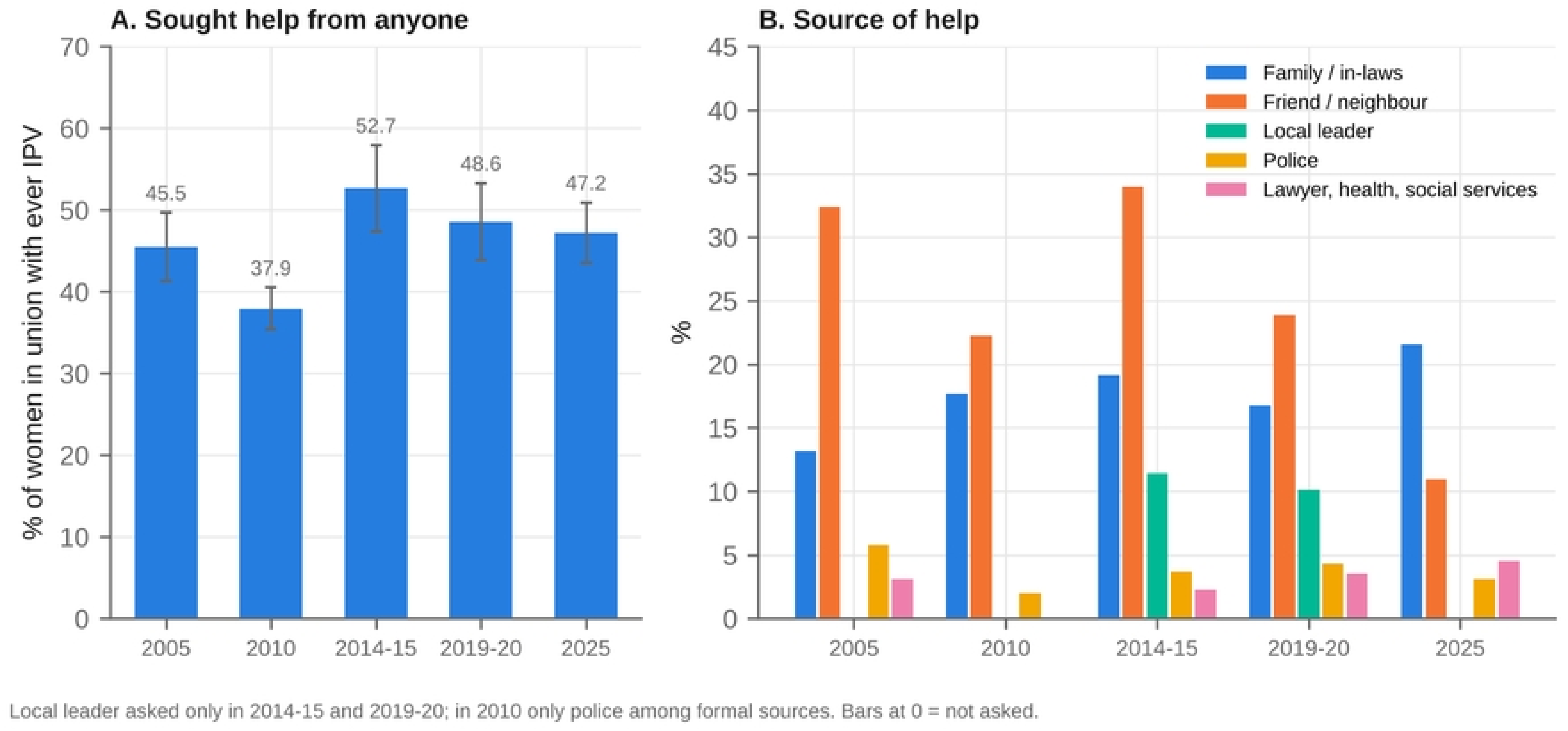
Help-seeking among women in union who ever experienced physical or sexual IPV, Rwanda, 2005–2025. Weighted percentages; the help-seeking questions refer to any physical or sexual violence. Sources not listed in a survey are shown as zero and marked in the figure note. In the pooled model for 2014–15 to 2025 (n=2,107; S9 Table), the odds of seeking help were lower in 2025 than in 2014–15 (aOR 0.64, 95% CI 0.49–0.84). Women who had experienced both physical and sexual IPV were more likely to seek help (aOR 1.80, 95% CI 1.39–2.34) and women who had experienced sexual IPV only much less likely (aOR 0.25, 95% CI 0.16–0.40) than women who had experienced physical IPV only. Recent IPV (aOR 1.62, 95% CI 1.27–2.06) and age 35–49 (aOR 1.46, 95% CI 1.03–2.08) were associated with seeking help, whereas education, wealth and residence were not.

**Table 5.** Help-seeking among women in union who ever experienced physical or sexual IPV, Rwanda DHS 2005–2025, % (95% CI).

| **Indicator, % (95% CI)** | **2005** | **2010** | **2014-15** | **2019-20** | **2025** |
|---|---|---|---|---|---|
| Women in union who ever experienced physical or sexual IPV and were asked (n) | 816 | 1,603 | 517 | 602 | 988 |
| Sought help from anyone | 45.5 (41.3-49.7) | 37.9 (35.4-40.5) | 52.7 (47.4-57.9) | 48.6 (43.9-53.3) | 47.2 (43.5-50.9) |
| Physical IPV only | 47.1 (42.1-52.1) | 33.8 (30.8-36.9) | 55.5 (49.7-61.1) | 47.0 (41.3-52.9) | 43.1 (38.8-47.4) |
| Sexual IPV only | 11.4 (4.0-28.5) | 15.6* | 11.7 (4.4-27.5) | 27.5 (15.3-44.4) | 22.4 (14.0-33.9) |
| Both physical and sexual IPV | 51.1 (43.5-58.6) | 51.5 (45.9-57.1) | 66.6 (56.1-75.7) | 62.5 (53.0-71.1) | 65.8 (58.1-72.7) |
| Own family or partner's family | 13.2 (10.6-16.2) | 17.7 (15.8-19.7) | 19.1 (15.7-23.1) | 16.8 (13.8-20.2) | 21.6 (19.0-24.4) |
| Friend or neighbour | 32.4 (28.7-36.3) | 22.3 (20.1-24.6) | 34.0 (29.6-38.7) | 23.9 (20.1-28.2) | 11.0 (8.7-13.7) |
| Local leader | NA | NA | 11.4 (8.4-15.3) | 10.1 (7.6-13.3) | NA |
| Police | 5.8 (4.2-7.9) | 2.0 (1.4-2.9) | 3.7 (2.3-5.8) | 4.3 (2.8-6.7) | 3.1 (2.1-4.7) |
| Lawyer, health worker or social services | 3.1 (1.7-5.6) | NA | 2.3 (1.3-3.9) | 3.5 (1.9-6.5) | 4.5 (3.2-6.5) |
| Any formal source (police, lawyer, health, social services) | 8.6 (6.4-11.5) | 2.0 (1.4-2.9) | 5.2 (3.6-7.5) | 7.4 (5.1-10.7) | 6.8 (5.2-9.0) |
| Religious leader | 0.2 (0.1-1.0) | NA | 0.8 (0.4-2.0) | 1.7 (0.8-3.5) | 1.3 (0.6-2.5) |

Weighted estimates. The help-seeking questions refer to any physical or sexual violence. Sources are not mutually exclusive. NA: source not listed in the questionnaire. \*Fewer than 25 unweighted cases; estimate unreliable.

### Sensitivity analyses

Results were robust (S10 Table). The 2025 association with a partner who was often drunk was aOR 22.68 in interviews with no one else present, 22.18 with the harmonised outcome and 21.28 without weights; polygyny and decision-making remained associated in all three. In the pooled model restricted to 2014–15 to 2025, the odds of IPV in 2025 were higher than in 2014–15 but the difference was not statistically significant (aOR 1.20, 95% CI 1.00–1.45; p=0.053). With the harmonised outcome the survey effects were similar to the main pooled model (2025 versus 2005: aOR 1.46, 95% CI 1.24–1.71).

### Projection to 2050

Excluding the 2010 outlier, the trend in past-12-month physical or sexual IPV was flat (slope +0.0044 logits per year; p=0.482). The main model projects a prevalence of 24.7% (95% PI 17.8–33.3) in 2030 and 26.4% (95% PI 13.9–44.3) in 2050 (Fig 6, S11 Table). The alternative models give central projections of 18.1% (all surveys) and 26.4% (random walk) in 2050, with very wide intervals. None of the models projects the elimination of IPV targeted by the Sustainable Development Goals.

**Fig 6.**
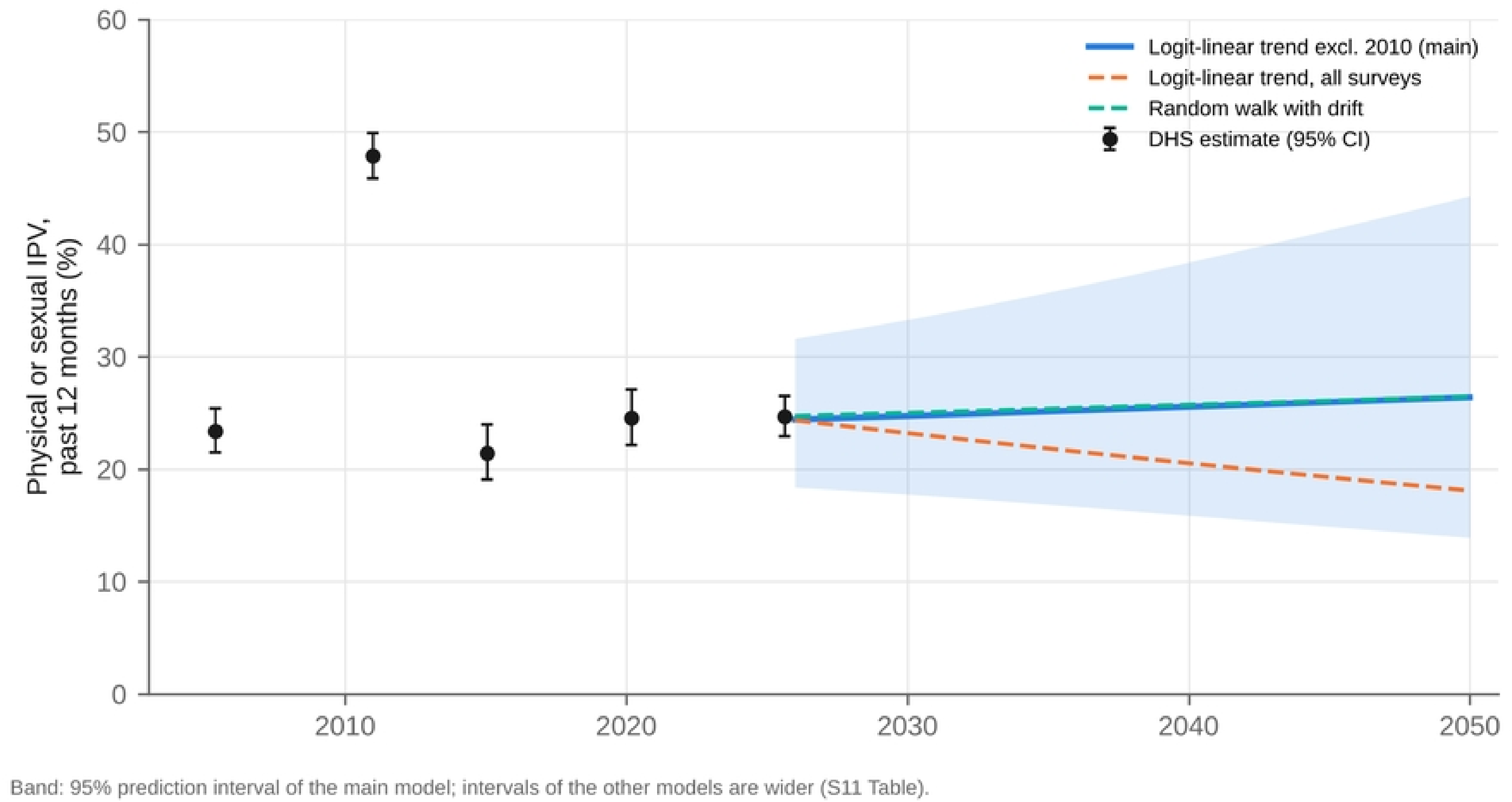
Observed and projected past-12-month physical or sexual IPV among women in union, Rwanda, 2005–2050. Points: survey estimates with 95% confidence intervals. Lines: projections from the main model (logit-linear trend excluding 2010, with 95% prediction interval) and two alternative models (S11 Table).

## Discussion

Using all five Rwanda DHS rounds with a domestic violence module, we found that about one in four women in union experienced physical or sexual IPV in the year before each survey and that this share did not fall between 2005 and 2025. Once the large changes in the characteristics of women and their partnerships were accounted for, the risk of IPV in 2025 was higher than in 2005. Emotional IPV and controlling behaviours increased. The partner’s alcohol use was by far the strongest determinant, and its association with IPV grew stronger over time. About half of women who experienced IPV sought help, almost always from family or friends, and fewer than one in ten turned to formal services.

The absence of a decline is notable given Rwanda’s legal and institutional response to gender-based violence [27]. Our estimates are above the WHO estimate that about one in five ever-partnered women in sub-Saharan Africa experienced IPV in the past year [1,2], and our 2014–15 to 2019–20 results agree with an earlier comparison of these two surveys [32]. Global evidence shows that laws and services are necessary but not sufficient to reduce IPV, and that prevention requires programmes that change norms and relationships at scale [52,53]. The Rwandan trials of couples training and community activism reduced IPV in intervention communities [28,29], and similar approaches have worked elsewhere in East Africa [54,55], but national coverage of such programmes remains limited. Our decomposition suggests that social and economic development alone will not reduce IPV: the gains from compositional change were cancelled by stronger associations of IPV with alcohol use and with women’s exclusion from decisions.

The 2010 estimate was about twice as high as the estimates from the other four surveys. Thomson et al. described the same doubling between 2005 and 2010 and suggested that it could reflect both greater willingness to report violence after the 2008 law and a real rise linked to disrupted gender roles [27]. The return to 2005 levels in 2014–15, with little change in population characteristics, and the decomposition showing that the 2010–2025 fall was almost entirely unexplained by composition, point to a level shift specific to the 2010 survey. The 2010 module was shorter and omitted the emotional and controlling-behaviour questions that precede the physical violence items in the other rounds, and differences in question context, interviewer training or field procedures cannot be excluded. We therefore based the main projection and the FULL-covariate pooled model on the other four surveys, and the main conclusions did not depend on 2010.

The association of IPV with a partner’s drunkenness was very strong and grew over time, in line with meta-analyses and African studies [15,20,21]. As the share of partners who drink fell, those who still get drunk may be a more selected group with heavier drinking and other risk behaviours. Alcohol can trigger violence directly and also marks controlling and inequitable relationships [14,17]. Because the alcohol question was answered by the woman, women who experience violence may also report their partner’s drinking more readily. Even so, the size and consistency of the association across all survey rounds and all outcomes make harmful alcohol use a clear target. Alcohol policies and the integration of alcohol reduction into couples and community programmes deserve priority.

Women who took part in fewer household decisions had higher odds of IPV, as reported in other countries [25]. This association could reflect both a cause and a consequence of violence, since violent partners may also restrict decisions. Polygyny, cohabitation without marriage and witnessing violence against one’s mother were also associated with IPV, in line with multi-country analyses [15,16,18]. The richest women had lower odds, but education and employment were not protective after adjustment, consistent with reviews showing that women’s economic resources can either reduce or increase their risk [22,23]. Justification of wife-beating fell sharply over the period, but among women who still held this view the association with IPV persisted, and the community-level analysis suggests that norms and poverty cluster with IPV within communities [19,24].

The rise in emotional IPV and controlling behaviours deserves attention. Part of the increase between 2005 and 2014–15 is likely due to the added emotional item, but the increase continued between 2014–15 and 2025, when the questions were the same. Greater awareness of psychological abuse could make women more likely to report it, but emotional abuse may also have replaced some physical violence. Emotional IPV has its own effects on mental health [7,8] and should be monitored alongside physical and sexual IPV.

Help-seeking was low and informal. Fewer than one in ten women used police, health, legal or social services, similar to levels reported across developing countries [34,35]. The decline in help from friends and neighbours in 2025 and the lower odds of seeking help in 2025 than in 2014–15 suggest that informal networks may have weakened. Women who had experienced sexual violence only were the least likely to seek help, reflecting the stigma and the normalisation of sexual coercion in marriage. In 2005, half of women who never sought help said that it would be of no use. Qualitative work in Rwanda shows that women weigh the economic and social costs of disclosure [33]. Expanding Isange One Stop Centres and gender desks will not be enough unless women believe that seeking help will make a difference; routine enquiry in health services and community-based referral are possible routes.

### Strengths and limitations

This study used five nationally representative surveys covering 20 years, with standardised questions, trained interviewers and safety protocols. We reproduced all 48 published DHS IPV indicators, used design-based methods throughout and combined trend, determinant, multilevel, decomposition and projection analyses. Several limitations should be considered. First, the surveys are cross-sectional, so associations cannot be interpreted as causal; this applies particularly to decision-making and partner alcohol use, which were reported by the woman. Second, IPV is under-reported, and changes in willingness to disclose over time could affect trends [34]. Third, the questionnaires changed between rounds: the 2010 module was shorter, emotional IPV items increased, some covariates were missing in some rounds and the help-seeking questions cover violence by anyone. We handled these by using harmonised outcomes and covariate sets and by sensitivity analyses, but residual differences in measurement may remain. Fourth, the decomposition assumes that the model is correctly specified, and some bootstrap replicates failed to converge in one comparison. Fifth, projections based on four or five survey points are uncertain and assume that recent trends continue; they should be read as scenarios. Finally, the study was restricted to women currently in union, as decided a priori; results may not apply to formerly partnered women, who may face higher risks.

## Conclusions

Over two decades of rapid development in Rwanda, physical or sexual IPV among women in union did not decline and, after accounting for changes in the characteristics of women and their partnerships, the underlying risk increased. Emotional abuse and controlling behaviours rose. Harmful alcohol use by partners is the main modifiable determinant, followed by women’s exclusion from household decisions, polygyny and norms that accept violence. Most survivors rely on family and friends, and formal services reach few. Without scaled-up prevention that addresses alcohol, gender relations within couples and community norms, together with more accessible services, IPV is projected to remain at about one in four women in union in 2050, far from the Sustainable Development Goal target.

## Data Availability

The data underlying this study are the Rwanda Demographic and Health Surveys 2005, 2010, 2014–15, 2019–20 and 2025, available from the DHS Program (https://dhsprogram.com/data/) to registered users after approval of a short research proposal. The authors had no special access privileges other researchers can obtain the data in the same way.

## Acknowledgments

We thank the DHS Program (ICF) and the National Institute of Statistics of Rwanda for access to the data, and the women who took part in the surveys.

## Supporting information

**S1 Checklist.** STROBE checklist for cross-sectional studies.

**S1 Table.** Reproduction of published DHS IPV indicators (DHS reporting population: ever-married women 2005–2019-20, ever-partnered women 2025).

**S2 Table.** Missing covariate data, model fit and collinearity diagnostics.

**S3 Table.** Past-12-month physical or sexual IPV by characteristics, women in union, Rwanda DHS 2005–2025, % (95% CI).

**S4 Table.** Adjusted odds ratios for past-12-month physical or sexual IPV, women in union, Rwanda DHS 2005, 2010, 2014–15 and 2019–20.

**S5 Table.** Pooled survey logistic regression models (P1, P2) and tests of effect modification by survey.

**S6 Table.** Two-level random-intercept logistic models, women in union, Rwanda DHS 2025.

**S7 Table.** Multivariate decomposition of change in past-12-month physical or sexual IPV: detailed components.

**S8 Table.** Adjusted odds ratios for secondary outcomes, women in union, Rwanda DHS 2025.

**S9 Table.** Determinants of help-seeking among women in union who ever experienced physical or sexual IPV, pooled 2014–15 to 2025.

**S10 Table.** Sensitivity analyses (SA1–SA6).

**S11 Table.** Projections of past-12-month physical or sexual IPV to 2050 and model parameters.

**S1 Fig.** Past-12-month physical or sexual IPV by province, women in union, Rwanda DHS 2005–2025.

**S2 Fig.** Adjusted odds ratios from the pooled 2005–2025 model with core covariates (P1).

**S3 Fig.** Decomposition of the change in past-12-month physical or sexual IPV into composition and effects.

